# A Performance-based Chronotype Reveals Circadian Phase beyond Sleep-Wake Behavior: Implications for Academic Performance

**DOI:** 10.64898/2026.12.16.26370609

**Authors:** Kangmin Lee, Yun Min Song, Renske Lok, Roelof A. Hut, Anthony J. Hand, Svetlana Maskevich, Lin Shen, Joshua Wiley, Bei Bei, Jae Kyoung Kim

## Abstract

Circadian phase is a key determinant of physiological rhythms, cognitive performance, and alignment with daily demands. Dim light melatonin onset (DLMO) provides a standard biomarker of circadian phase but requires controlled and repeated sampling. Here, we develop a wearable- and mobile-friendly framework for estimating circadian phase and assessing its alignment with real-world schedules. Specifically, we introduce the Objective Performance Chronotype (OPC), derived by integrating a two-process model of sleep regulation with psychomotor vigilance test (PVT) data to identify systematic deviations between model-predicted and observed performance. Combining OPC with sleep timing improved estimation of individual circadian phase, in agreement with the DLMO measurements in a controlled, forced desynchrony cohort of adults (N=6). Applying this framework to adolescents (N=128), we find that later estimated circadian phase is associated with lower national university entrance exam ranks in Australia, whereas such relationships are not observed with conventional chronotype measures. Together, these findings provide a scalable framework for quantifying circadian phase and assessing alignment with real-world schedules.

**Author Summary:** Understanding how internal biological time shapes real-world performance requires measuring circadian phase accurately and at scale. Current methods cannot do both: laboratory biomarkers are accurate but burdensome, whereas behavioral chronotype measures are scalable but physiologically incomplete. We developed Objective Performance Chronotype, a framework that combines wearable-derived sleep timing, mobile psychomotor vigilance test, and mathematical modeling to estimate circadian phase beyond sleep-wake behavior. Together with sleep timing, this estimate tracks individual variation in dim light melatonin onset, the gold-standard marker of circadian phase, and identifies delayed circadian phase as a predictor of lower university entrance examination ranks in adolescents, while conventional chronotype measures show no such association. Our approach provides a practical route to studying circadian alignment and its consequences in everyday life.

## Introduction

Circadian (∼24 h) rhythms govern a wide range of physiological and behavioral functions [1, 2], including hormone secretion [3], cognition [4], attention [5], and physical performance [6]. These rhythms are tightly regulated by the internal timing of the circadian system, known as the circadian phase. Accordingly, aligning daily activity and rest with circadian phase is essential for both health and performance. Disruption of this alignment, termed circadian misalignment, is associated with adverse mental health outcomes [7, 8], metabolic disorders [9], chronic diseases [10, 11], impaired cognitive performance [12], reduced academic achievement [13], and decreased occupational productivity [14]. Circadian misalignment often arises when externally imposed schedules, such as school or work timetables, are misaligned with an individual’s biologically preferred timing [14-16]. Therefore, accurately characterizing individual circadian phase is critical for optimizing both clinical outcomes and real-world performance.

Circadian phase is commonly assessed using dim light melatonin onset (DLMO), the gold standard marker that defines the onset of biological night [17]. However, direct assessment of DLMO requires controlled laboratory conditions and repeated sampling, making it impractical for large-scale or real-world applications. Several biological alternatives have been developed to reduce this burden, using blood transcriptomics [18, 19], plasma metabolomics [20], and hair follicle assays [21, 22], yet all require laboratory infrastructure that limits their applicability.

Accordingly, preferred timing of activity or sleep has been widely used as a laboratory-free behavioral proxy for circadian phase [23], conventionally assessed using the Morningness-Eveningness Questionnaire (MEQ) [24] and sleep-corrected midsleep on free days (MSFsc) [25]. These measures primarily reflect sleep-wake patterns, which shape the profile of light exposure and thereby partially capture circadian entrainment [26]. With advances in wearable technology, sleep pattern based circadian phase estimation has become increasingly sophisticated, incorporating mathematical models of circadian rhythms [27-29] or machine learning approaches [30, 31]. However, circadian phase is also affected by intrinsic properties of the circadian system [32], here referred to as “physiological chronotype”, including intrinsic period and light sensitivity [33, 34] (Fig. 1a). Consequently, individuals under controlled settings with the same light exposure can exhibit markedly different circadian phases (up to 4-5 hours) due to variation in physiological chronotype [33, 35].

**Figure 1.**
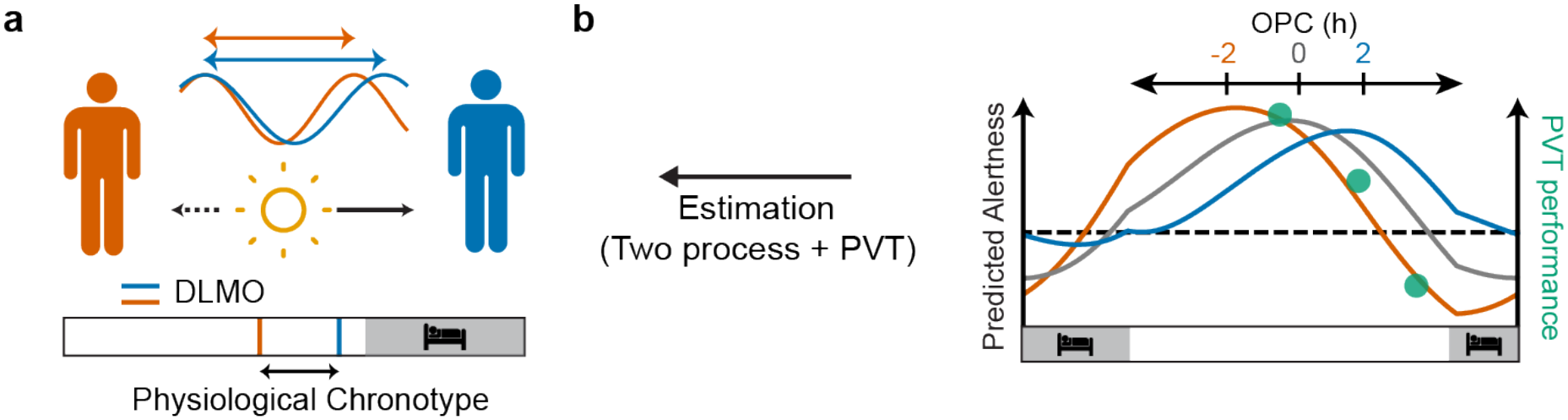
Schematic of a mathematical model-based approach for quantifying circadian phase beyond sleep-wake behavior. (a) Intrinsic circadian properties, such as intrinsic period (red and blue arrows) or light sensitivity (solid and dashed black arrows), can induce differences in circadian phase (DLMO) even under the same sleep-wake pattern. This intrinsic variability is referred to as physiological chronotype (bottom, two-sided arrow). (b) To infer inter-individual differences in circadian phase beyond what can be explained by sleep-wake patterns alone, we combined a mathematical sleep model (two-process model) with objective performance measures, psychomotor vigilance test (PVT). OPC is estimated as the time shift of the model-predicted alertness curve that best explains PVT performance. Three solid curves represent alertness curves for OPC values of -2 h (red), 0 h (grey) and +2 h (blue).

This intrinsic variability may underlie inconsistencies in studies examining associations between sleep-wake-based proxies of circadian phase and real-world performance. While some studies report reduced academic or physical performance among individuals with later diurnal preference [13, 36, 37], others found weak or inconsistent associations [38-40]. Notably, in controlled settings such as elite athletic training, biological markers of circadian phase better explain differences in well-being than diurnal preference [41]. These observations highlight a key unmet need: a scalable, physiology-based measure that captures individual circadian phase beyond sleep-wake behavior, without relying on burdensome laboratory assessments.

Here, we propose a scalable, real-world approach for quantifying a proxy for physiological chronotype, termed the Objective Performance Chronotype (OPC), by integrating wearable-derived sleep-wake patterns with mobile-accessible performance data from the psychomotor vigilance test (PVT). PVT performance, which is influenced by sleep pressure and circadian rhythms [42-44], can be predicted from an individual’s sleep-wake schedule within the mathematical two-process model of sleep regulation [45-47]. However, systematic deviations often arise between model-predicted alertness (derived as circadian drive minus sleep pressure, Fig. 2a, b) and observed PVT performance: deviations not explained by sleep-wake behavior alone. We hypothesized that these deviations arise from inter-individual differences in intrinsic circadian properties, the physiological chronotype (Fig. 1a). Accordingly, we estimated the time shift of predicted alertness curve that best explains observed PVT performance, yielding OPC (Fig. 1b).

**Figure 2.**
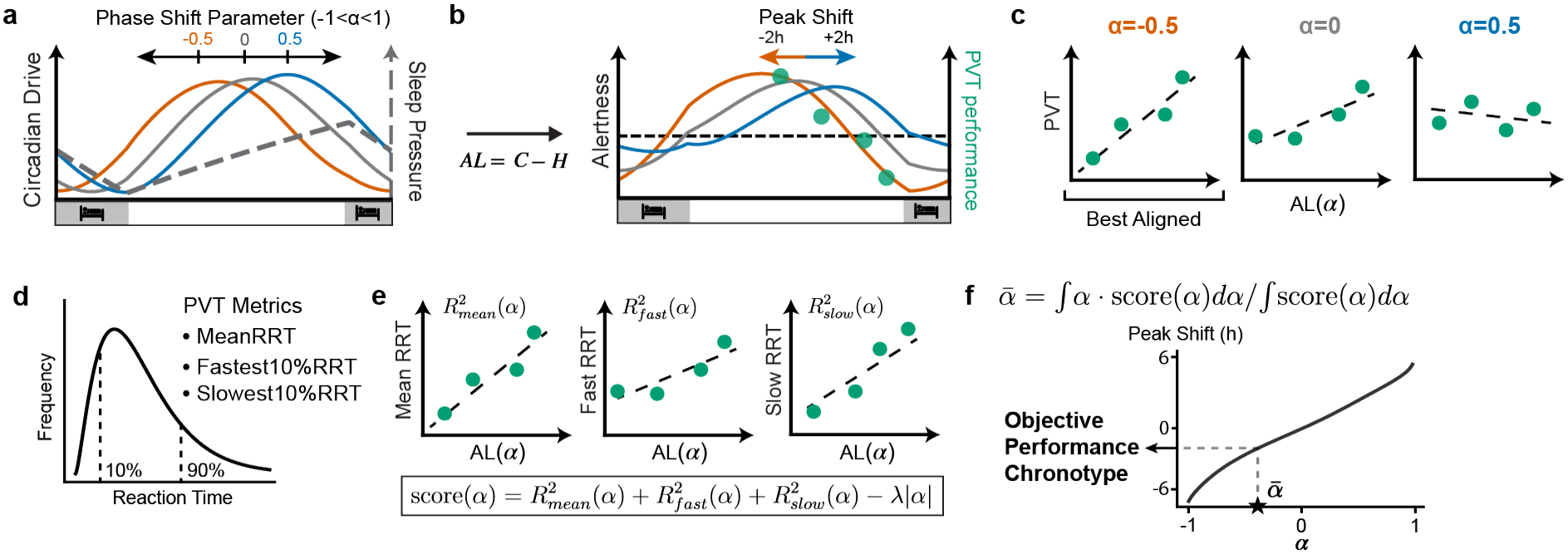
A framework for estimating Objective Performance Chronotype (OPC) from circadian modulation of PVT performance. **(a)** The mathematical model uses observed sleep-wake patterns (bottom gray and white regions) to simulate homeostatic sleep pressure *H* (dashed line) and circadian drive *C* (solid lines). The circadian drive can be advanced (red line) or delayed (blue line) depending on a phase-shift parameter *α*. (b-c) Then, across different *α* values, model-derived alertness (*AL*(*t*, *α*) = *C*(*t*, *α*) − *H*(*t*)) is compared with PVT performance (green dots) (b) to identify the phase that best explains performance variability, where *α* = −0.5 best explains PVT in this example (c). (d) To robustly capture vigilance performance, three complementary PVT metrics were analyzed: mean RT, fastest 10% RT, and slowest 10% RT (all metrics were calculated as the mean of reciprocal reaction times, RRT). **(e)** For each α, linear regression was performed between AL and PVT for each PVT metric. An explanatory score was computed by summing the three R² values with a regularization term penalizing extreme phase shift (−λ|α|). (f) Then a representative phase parameter (*ᾱ*, star mark) was defined as the score-weighted mean of α (upper equation). This value was converted to hours by quantifying the shift in peak alertness (solid curve) under *ᾱ*, defining the OPC (left arrow).

We applied this framework to an adult forced desynchrony cohort (N=6) [48] and an independent Australian adolescent cohort (N=128, STEPS cohort) [49, 50]. We first demonstrate that the combination of OPC and habitual sleep timing could capture individual’s DLMO in the forced desynchrony cohort (N=6). We then find that later circadian phase, estimated from the combination of OPC and habitual sleep timing, is associated with significantly lower national university entrance examination ranks in the STEPS cohort, whereas conventional sleep-wake-based chronotype measures (e.g., MEQ and MSFsc) show no such association. This relationship might be driven by increased misalignment between optimal alertness timing and the school schedule in individuals with later circadian phase. Together, these findings establish OPC as a scalable, real-world framework for estimating circadian phase and quantifying alignment with daily schedules, with applications in mobile and wearable-based digital health.

## Results

### A framework for estimating Objective Performance Chronotype (OPC) from circadian modulation of PVT performance

We propose a framework to estimate variation in circadian phase beyond what can be explained by sleep-wake patterns alone. Using observed sleep data, we simulate the mathematical sleep model (circadian drive *C*(*t*, *α*) and homeostatic sleep pressure *H*(*t*)) under varying phase shift parameter α (Fig. 2a). This parameter advances (Fig. 2a, red line) or delays (Fig. 2a, blue line) circadian drive, shifting the predicted alertness *AL*(*t*, *α*) (= *C*(*t*, *α*) − *H*(*t*) [51]) and its peak timing (Fig. 2b; see Methods for details on sleep model and phase shift parameter). To determine an individual’s optimal phase-shift parameter, we compared predicted alertness with observed PVT performance (Fig. 2b, c). Specifically, we performed linear regression between PVT performance and *AL*(*t*, *α*) at the time of each PVT test and evaluated how well each value of *α* explained day-to-day variation in PVT performance (Fig. 2c).

To robustly capture variation in PVT performance under real-world testing conditions, we considered three PVT metrics: mean reaction time, fastest 10% reaction time, and slowest 10% reaction time (Fig. 2d). Each metric was calculated as the mean of reciprocal reaction times, a standard PVT performance metric that exhibits high sensitivity to sleep loss and reduces the influence of exceptionally long reaction times [52]. For each candidate value of *α*, a linear regression was performed between *PVT* and *AL*(*α*) for all three metrics (Fig. 2e, upper panels). The *R*^2^ values from the three regressions were then summed to represent the overall explanatory power of that *α* (Fig. 2e, lower equation). Each *R*^2^ was included only when *PVT* and *AL*(*α*) showed a positive correlation because PVT performance is expected to be improved with higher alertness. Finally, a small regularization term *λ*|*α*| (*λ* = 0.05, see Methods for detail) was subtracted from the summed *R*^2^ to penalize extreme phase shifts, with negative values truncated to zero, yielding the final explanatory score for each candidate *α* (Fig. 2e, lower equation).

For each individual, this procedure yields a score for every candidate value of *α*. The score quantifies how well each phase shift explains the observed PVT performance, so higher-scoring *α* values are more plausible estimates of the individual’s circadian phase. To obtain a robust estimate, we computed a score-weighted mean, denoted ᾱ (Fig. 2f, upper equation and star mark in lower panel), rather than selecting the single value of *α* with the highest score. ᾱ was set to zero if all candidate scores were zero. This approach serves as a pragmatic smoothing strategy, giving greater weight to phase shifts that better explain the PVT data while reducing sensitivity to fluctuations in the score profile (see Methods for details).

Finally, because *α* is a model parameter rather than a direct time measure, we converted ᾱ into units of hours by calculating how much it shifts the peak timing of predicted alertness curve (Fig. 2b). The resulting mapping from *ᾱ* to peak shift (Fig. 2f, solid curve) defines the Objective Performance Chronotype (OPC; Fig. 2f, left arrow), which represents the time shift in an individual’s daily alertness profile relative to the sleep-wake-based model prediction. Model simulations further demonstrated that OPC can represent a broad range of intrinsic variability in light sensitivity and intrinsic circadian period (Fig. S1)

### OPC complements sleep timing in predicting circadian phase

We next tested whether OPC captures individual variation in circadian phase, as measured by DLMO. Although sleep timing is a major determinant of circadian phase, individuals exposed to the same sleep-wake and light-dark schedule may still differ in DLMO because of intrinsic physiological differences (Fig. 3a). We therefore hypothesized that OPC would explain the advance or delay of DLMO beyond what is expected from sleep timing alone.

**Figure 3.**
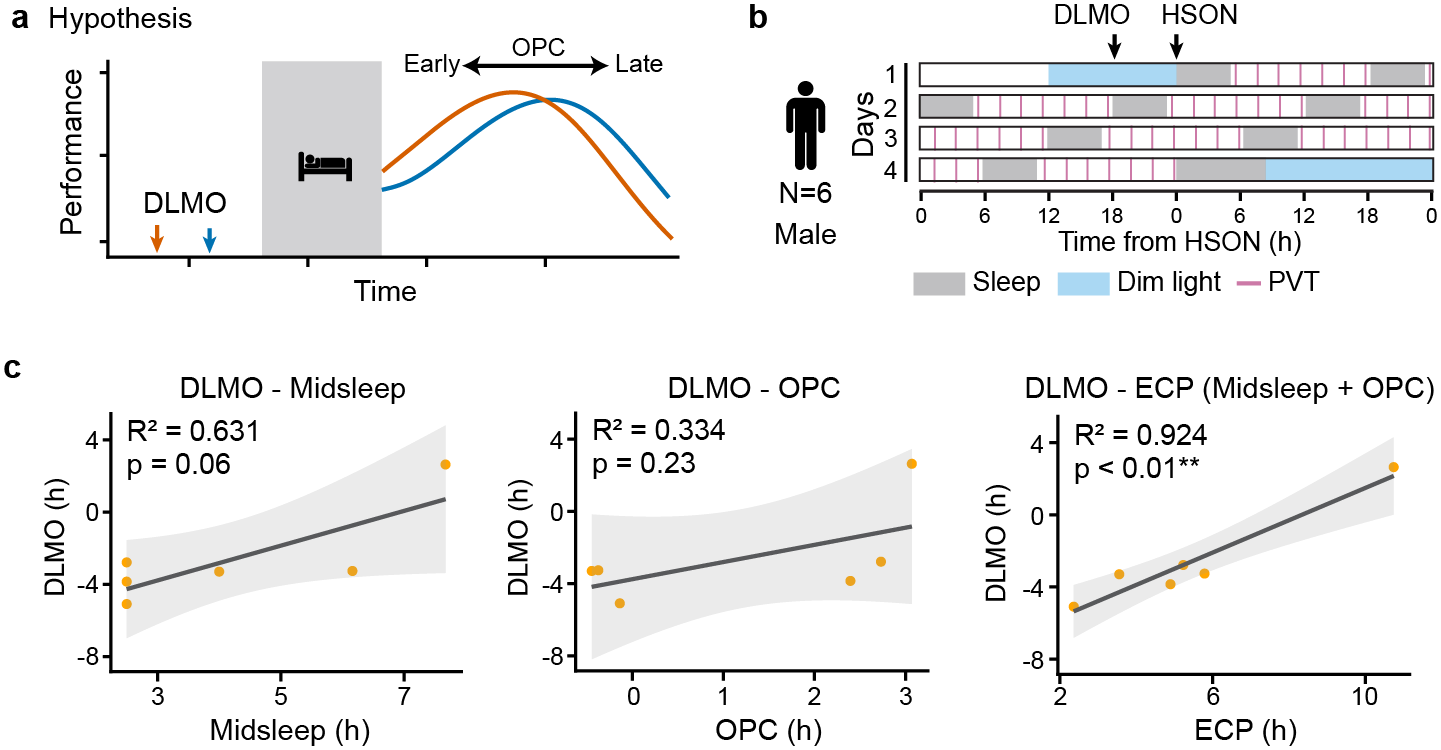
OPC complements sleep timing in predicting circadian phase. **(a)** For individuals with the same sleep pattern, differences in OPC may account for advances or delays in dim light melatonin onset (DLMO), reflecting variation beyond sleep-wake behavior. **(b)** Six male participants completed four cycles of a 5:13 sleep-wake schedule under two experimental light conditions (6 and 1300 lux) in a within-subject crossover design. DLMO was measured prior to the forced desynchrony protocol, with the sampling schedule determined relative to habitual sleep onset (HSON). OPC was estimated from PVT data collected seven times during each wake episode. **(c)** Associations of DLMO timing with habitual midsleep timing (left), OPC (middle), and their combination (right). Habitual midsleep and OPC each explained only a modest fraction of the variance in DLMO timing, whereas their combination explained most of the variance. Grey shades are 95% confidence interval. DLMO = 0 h indicates that DLMO occurs at midnight.

To test this hypothesis, we analyzed DLMO and PVT data from a forced desynchrony experiment (Fig. 3b) [48]. Six healthy male participants completed four cycles of a 5:13 sleep-wake schedule under two experimental light conditions (6 and 1300 lux) in a within-subject crossover design. DLMO was measured prior to the forced desynchrony protocol, relative to their habitual sleep onset. OPC was estimated from PVT data collected seven times during each wake episode (28 sessions per condition, 56 sessions across both conditions). We found that midsleep and OPC respectively explained a modest fraction (*R*^2^ = 0.631, 0.334, and *β* = 0.96(−0.06,1.99), 0.95(−0.82,2.73) respectively. Values inside the parentheses represent 95% confidence interval.) of DLMO variance (Fig. 3c, left and middle). However, neither association reached statistical significance (both *p* > 0.05), potentially reflecting the limited sample size.

To investigate whether OPC provides complementary information to midsleep for estimating circadian phase, we further defined the Estimated Circadian Phase (ECP) as midsleep plus OPC. ECP showed a strong association with DLMO, explaining 92.4% of its observed variance (*R*^2^ = 0.924, *p* < 0.01, *β* = 0.90 (0.53,1.25);Fig. 3c, right). To assess the incremental contribution of OPC beyond midsleep, we fitted a multivariable regression model including both midsleep and OPC as a separate predictor (Tab. S1). Adding OPC increased the adjusted *R*^2^ from 0.54 to 0.87, with a significant improvement in model fit (nested-model F-test, *p* = 0.04^∗^). Furthermore, the regression coefficients for midsleep and OPC did not differ significantly (equal-weight constraint test, F = 0.03, p = 0.86), indicating that the data were consistent with their equal weighting in ECP.

Given the small sample size (n = 6), we further performed influence diagnostics and leave-one-out sensitivity analyses to assess the robustness of the ECP–DLMO association (Tab. S2). These analyses identified one influential observation corresponding to the participant with the latest DLMO. Excluding this participant weakened the association, which was no longer statistically significant (R² = 0.59, p = 0.135).

Together, these findings provide preliminary evidence that OPC captures information about circadian phase not fully reflected in midsleep, potentially improving the estimation of absolute circadian timing when combined with sleep–wake behavior. However, the sensitivity to an influential observation and the limited sample size warrant cautious interpretation and further validation in larger, independent cohorts.

### Removal of long-term trend improves OPC estimation from longitudinal PVT data

Having demonstrated the biological plausibility of the OPC as a measure of circadian phase, we next applied it in a real-world setting to both check its practical utility and its association with functional outcomes. We analyzed sleep (mean 28.7 nights) and PVT data (mean 23.1 completed sessions) from 128 participants in a community sample of Australian teenagers (STEPS cohort, Fig. 4a, Tab. S3, Tab. S5; see Methods for details on experimental design and data inclusion criteria) [49, 50]. The data collection period included two weeks during the school term followed by two weeks of vacation (Fig. 4b, left). Participants wore wrist-worn actigraphy to record sleep patterns and completed the Psychomotor Vigilance Test (PVT) on a tablet computer every afternoon (Fig. 4b, right).

**Figure 4.**
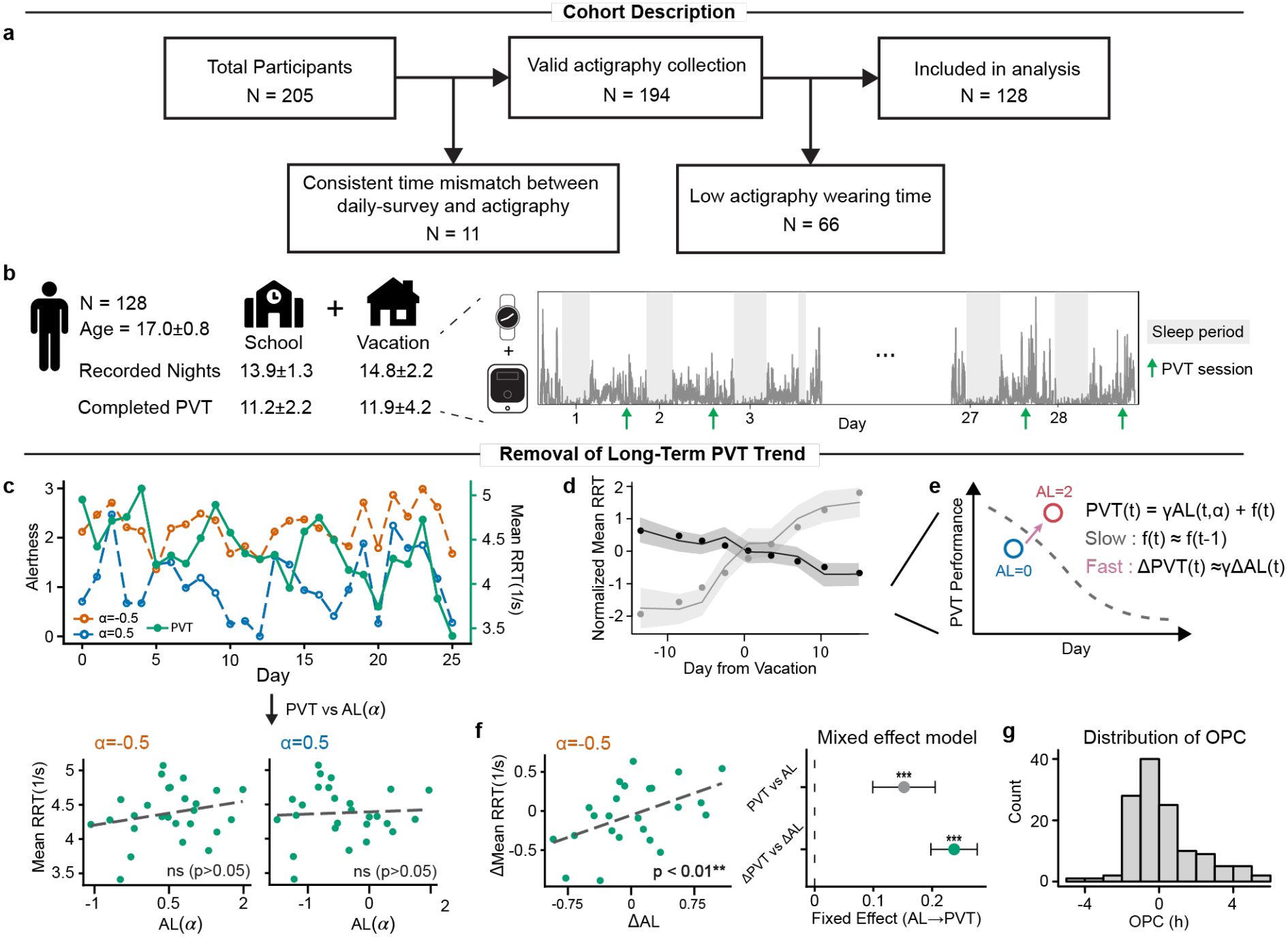
Removal of long-term trend improves OPC estimation from longitudinal PVT data. **(a)** Participant flow diagram for STEPS cohort. (b) The Australian teenager cohort included *N = 128* participants (mean age = 17.0 years). Participants wore actigraphy devices for approximately 28 days and completed repeated psychomotor vigilance task (PVT) assessments using tablet computers. An example of activity data and PVT session timing (green arrows) is shown (right). **(c)** For each individual, observed sleep patterns were used to simulate alertness using the two-process model under candidate phase-shift parameters (α). Longitudinal trajectories of PVT reaction time (RRT; solid) and model-derived alertness (dashed) evaluated at PVT testing times across different α values, are shown for a representative participant (upper). Direct correlations between PVT and alertness were often weak or non-significant (lower). **(d)** Growth mixture modeling revealed two patterns of PVT-RRT across the study period, indicating the presence of slow-varying components beyond daily alertness modulation. Solid dots, solid lines and shaded regions represent the observed means, model-predicted means, and 95% confidence intervals, respectively. **(e)** PVT performance is formulated as the combination of circadian dependent alertness (pink arrow) and a slowly varying trend component (dashed curve). Because long-term trends evolve more gradually than daily alertness fluctuations (*f*(*t*) ≈ *f*(*t* − 1)), differences between consecutive time points (ΔPVT and ΔAL) reduce the influence of slow trends and better isolate alertness-dependent variation ( Δ*PVT* (*t*) ≈ *γ*Δ*AL* (*t*, *α*)). **(f)** After differencing, ΔAL and ΔPVT showed significant correlations for specific α values (left). Across participants, linear mixed-effects modelling revealed a stronger fixed effect with reduced variability after removing slow trends (right; effect size and 95% confidence interval represented). **(g)** Distribution of OPC in the remaining 116 participants after excluding individuals with unstable OPC convergence, showing a skew toward later phases.

As described in the previous section, we simulated a sleep model (using both nocturnal sleep and naps) to predict real-time alertness and compared it with PVT performance (Fig. 4c, upper). However, for some individuals, alertness could not significantly explain PVT reaction time for any candidate value of *α* (*p* > 0.05; Fig. 4c, lower). To address this issue, we hypothesized that the repeated PVT measurements over the four-week monitoring period might contain a long-term trend that cannot be explained by daily fluctuations in alertness. This hypothesis was supported by growth mixture modeling (see Methods), which revealed two types of PVT trends among participants: increasing and decreasing performance (Fig. 4d, Tab. S4). Based on this observation, we reformulated PVT performance as the sum of a long-term (slow) trend component *f*(*t*) (Fig. 4e, dashed curve) and an alertness-dependent component *γAL*(*t*, *α*) (Fig. 4e, pink arrow).

To isolate the relationship between PVT performance and alertness, the contribution of the long-term trend must be removed. Instead of estimating a trend for each participant, we assumed that the long-term baseline trend changes more slowly than day-to-day alertness and PVT performance. Specifically, the difference in the trend component between consecutive time points, *f*(*t*) − *f*(*t* − 1), was assumed to be much smaller than the contribution of day-to-day variation in alertness, *γ*Δ*AL* (*t*, *α*) = *γ*(*AL*(*t*, *α*) − *AL*(*t* − 1, *α*)). Under this assumption, the relationship between PVT and alertness can be approximated as Δ*PVT* (*t*) ≈ *γ*Δ*AL* (*t*, *α*) (Fig. 4e). This transformation improves the alignment between Δ*PVT* and Δ*AL*(*α*) for some values of *α* (Fig. 4f, left). Consistently, the linear mixed-effects modelling with participant-specific random slopes showed Δ*AL*(*α*) exerted a stronger fixed effect on Δ*PVT* with reduced variability compared to the original *PVT* − *AL*(*α*) relationship (Fig. 4f, right; see Methods for detail). Although both approaches estimate the same underlying phase-shift parameter, the differencing procedure represents a methodological adaptation to longitudinal data that was not employed in the previous DLMO validation experiment.

Based on this finding, we used *ΔPVT* (Number of valid consecutive PVT pairs=18.75 ± 6.41, 10th-90th percentiles: 9-25, after quality control and exclusion of invalid observations; see Methods) and Δ*AL*(*α*) to define the OPC in the longitudinal setting of STEPS cohort. We further evaluated the stability of OPC by examining the convergence of its estimates and excluded 12 individuals with unstable convergence (see Methods for detail). There were no significant differences between excluded and remaining participants on their demographic, sleep and PVT characteristics (Tab. S5). The distribution of the remaining OPC estimates was skewed towards a later phase (Fig. 4g), which may reflect the tendency for adolescents to experience a delayed circadian phase [53].

### OPC is dissociated from sleep behavior-related chronotypes and sleep metrics

Because OPC is constructed to capture inter-individual differences in circadian phase beyond sleep-wake patterns, we expected it to be dissociated from sleep behavior-related chronotypes (Fig. 5a). Consistent with this expectation, OPC showed no significant association with both MEQ (*R*^2^ = 0.005, *p* = 0.505, *β* = 0.346(−0.681,1.372)) and MSFsc (*R*^2^ = 0.000, *p* = 0.972, *β* = −0.003(−0.141,0.136)), whereas MEQ and MSFsc were significantly correlated (*R*^2^ = 0.162, *p* < 0.001, *β* = −0.062(−0.088, −0.036)) with each other.

**Figure 5.**
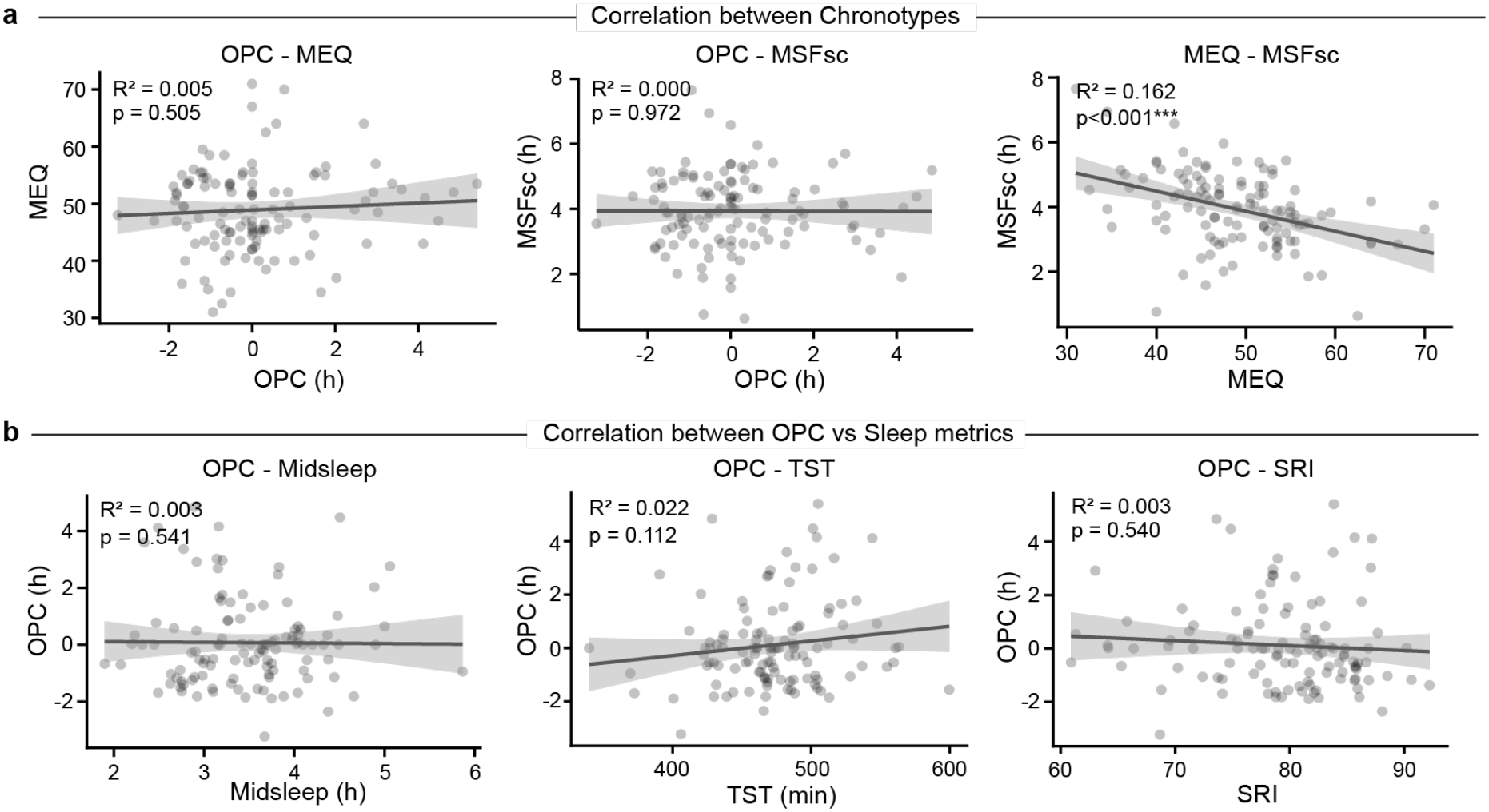
OPC is dissociated from sleep behavior-related chronotypes and sleep metrics. **(a)** Correlation analyses show no significant associations between OPC and the two behavioral chronotype measures, MEQ and MSFsc (left two panels), whereas MEQ and MSFsc are significantly correlated (right). **(b)** Consistently, no significant associations are found between OPC and midsleep time, TST, or SRI. These correlations are descriptive and reported p-values are unadjusted for multiple comparisons.

Further supporting this dissociation, we examined its association with three sleep metrics (Fig. 5b). Correlation analysis revealed that midsleep time (*R*^2^ = 0.003, *p* = 0.541, *β* = −0.132(−0.559,0.295)), total sleep time (TST; *R*^2^ = 0.022, *p* = 0.112, *β* = 0.006(−0.001,0.013)) and sleep regularity index (SRI; *R*^2^ = 0.003, *p* = 0.540, *β* = −0.014(−0.060,0.032)) [54] were not significantly (p>0.05) correlated with OPC. In contrast, MEQ was significantly correlated with SRI (*R*^2^ = 0.156, *p* < 0.001, *β* = 0.455(0.258,0.651)), and MSFsc with both TST (*R*^2^ = 0.074, *p* = 0.003, *β* = −0.008(−0.013, −0.003)) and SRI (*R*^2^ = 0.070, *p* = 0.004, *β* = −0.047(−0.078, −0.015); Fig. S2).

### ECP resolves inconsistent associations between chronotype and academic performance under fixed school schedules

The relationship between chronotype and academic performance has been inconsistent across previous studies [38, 39]. One possible explanation is that conventional chronotype measures primarily capture sleep-wake behavior but may miss physiological differences in circadian phase that affect when individuals are most alert. We therefore tested whether incorporating OPC, a physiology-based component of circadian phase, could reveal associations with academic performance that are not captured by behavior-based chronotype alone.

We examined a subset of participants with stable OPC estimates (N=116) who provided reports on the Australian college entrance examination (N=88; Fig. 6a, left). No significant differences in demographic, sleep, or circadian characteristics were observed between participants with and without available examination results (Tab. S6). Conventional chronotype measures, MEQ and MSFsc, were not significantly associated with exam ranks (both *p* > 0.1; Fig. S3). In contrast, delayed OPC was significantly associated with lower examination ranks (*R*^2^ = 0.116, *p* = 0.002, *β* = −0.075 (−0.120, −0.030)), as was delayed midsleep timing although with weaker explanatory power (*R*^2^ = 0.049, *p* = 0.038, *β* = −0.124 (−0.241, −0.007); Fig. 6a, middle two panels). When these two components were combined into ECP (= midsleep + OPC), the association became stronger (*R*^2^ = 0.174, *p* < 0.001, *β* = −0.094 (−0.138, −0.050); Fig. 6a, right), consistent with the idea that academic performance under fixed school schedules depends on both behavioral sleep timing and physiological circadian differences. To assess the incremental contribution of OPC beyond midsleep, we fitted a multivariable model including both predictors (Tab. S7). Adding OPC significantly improved model fit (adjusted R²: 0.038 to 0.162; nested-model F-test, *p* < 0.001^∗∗∗^). The coefficients of midsleep and OPC did not differ significantly (equal-weight constraint test, *p* = 0.364), consistent with the use of equal weights in ECP.

**Figure 6.**
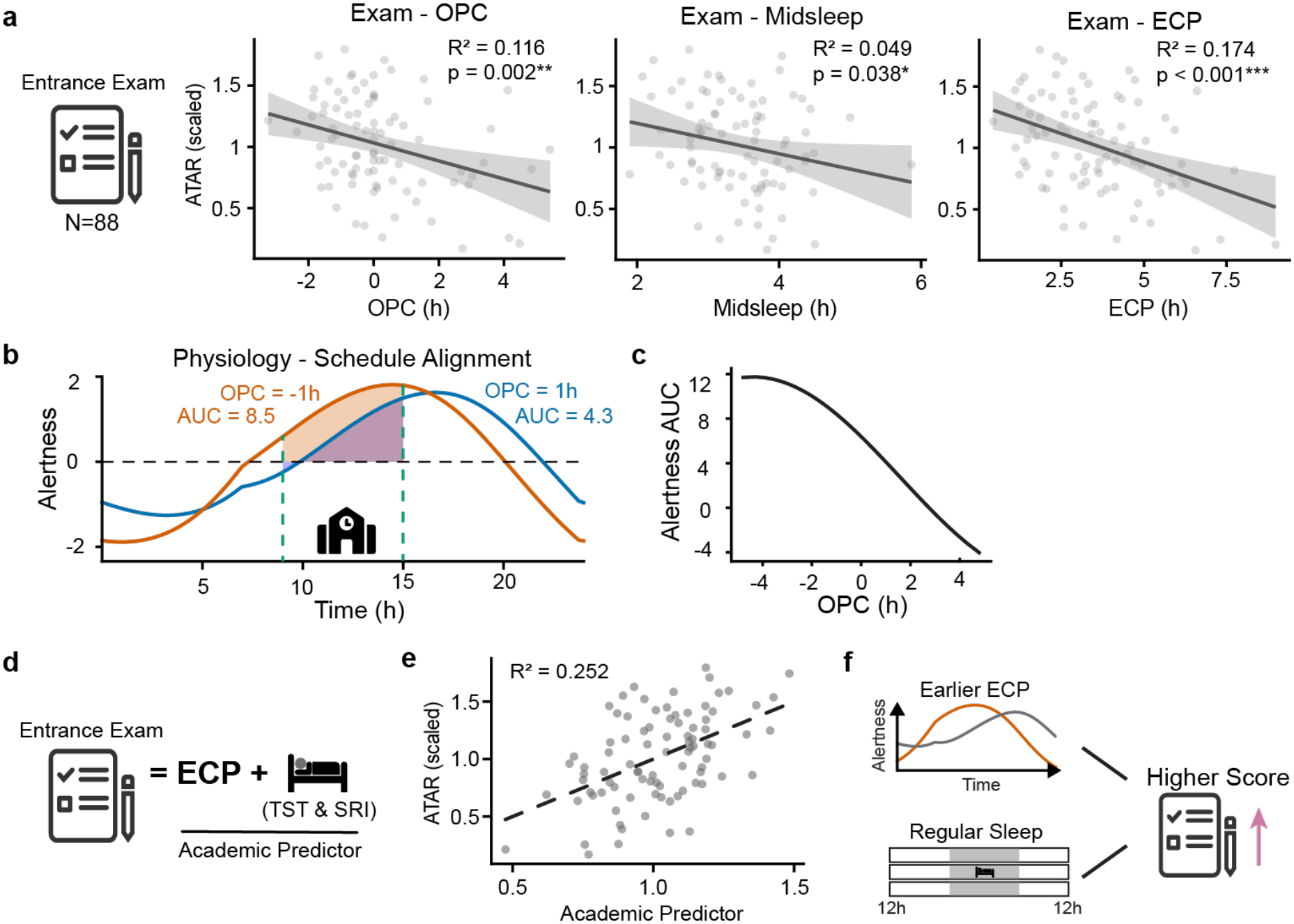
ECP resolves inconsistent associations between chronotype and academic performance under fixed school schedules. **(a)** A subset of participants (*N* = 88) completed a national university entrance examination 3–33 months after the longitudinal monitoring period (median: 18 months; SD: 8.82 months; 10th–90th percentiles: 3–30 months). Reported p-values are unadjusted for multiple comparisons. Delayed OPC and midsleep is significantly associated with lower examination ranks (Australian Tertiary Admission Rank, ATAR. Log transformed for normality, see Methods for details; middle two panels). ECP explains a greater proportion of variance in ATAR than either OPC or midsleep alone (right). **(b)** Physiological alignment with the school schedule is quantified by the area under the curve (AUC) of model-predicted alertness during typical school hours (09:00-15:00), simulated using the average school-day sleep pattern (23:45-06:57). (**c**) Delayed OPC results in reduced AUC of alertness during school hours. **(d)** To examine whether sleep habits provide additional predictive information, we constructed an academic predictor integrating ECP with sleep metrics (TST, TST^2^ and SRI) **(e)** This combined predictor, derived from a multivariable linear regression model, explained a larger proportion of variance (*R*^2^ = 0.252) in examination ranks. **(f)** This analysis suggests that earlier ECP and more regular sleep are associated with higher exam ranks.

We further conducted several sensitivity analyses to assess the robustness of OPC estimates and their associations with academic performance. First, we varied the convergence threshold used to assess OPC stability (Tab. S8). Both OPC and ECP remained significantly associated with examination ranks (p < 0.01) under more lenient (1 h or no exclusion) and more stringent (0.25 h) stability thresholds. Next, we evaluated the sensitivity of OPC estimates to the regularization penalty λ (Fig. S4). Although increasing regularization shifted some individuals’ OPC estimates toward zero (Fig. S4a), the associations of both OPC and ECP with academic performance remained significant under both weak (λ = 0.01; Fig. S4b) and strong (λ = 0.10; Fig. S4c) regularization. Finally, we quantified uncertainty in individual OPC estimates using bootstrap resampling (Fig. S5). After accounting for this estimation uncertainty using simulation-extrapolation (SIMEX), both OPC and ECP remained significantly associated with examination ranks, further supporting the robustness of our findings.

To understand why both components, sleep timing and OPC are needed to explain academic performance, we used the mathematical model to examine predicted alertness during school hours. Using the average school-day sleep pattern of the participating adolescents, from 11:45 PM to 6:57 AM, we calculated the area under the model-predicted alertness curve during school hours, from 9 AM to 3 PM (Fig. 6b). Even under the same sleep-wake schedule, differences in OPC shift the daily alertness profile, leading to different levels of predicted alertness during school hours (Fig. 6c). Thus, two students with similar sleep timing may experience different physiological alignment with the same school schedule if their OPC differs. Consistent with this, school-time alertness simulated using each participant’s sleep-wake pattern was significantly correlated with academic performance when personalized OPC was incorporated, but not when a default OPC of 0h was assumed (Fig. S6). This provides a possible explanation for why sleep timing, or conventional behavioral chronotype alone, may fail to capture performance-relevant circadian phase.

Finally, we asked whether additional sleep behaviors further improved the explanation of academic performance (Fig. 6d). A multivariable regression model including ECP, total sleep time (TST), quadratic term (TST^2^), and sleep regularity index (SRI) explained 25.2% of the variance in examination ranks (*R*^2^ = 0.252; Fig. 6e, Tab. S9). Earlier ECP was significantly associated with higher examination ranks (Fig. 6f), while greater sleep regularity showed a positive but statistically marginal association (*p* = 0.060). Furthermore, the multivariable model improved the adjusted R² compared with the ECP-only model (0.216 vs. 0.164), with a statistically significant improvement in model fit (nested-model F-test, *p* = 0.041). Lastly, we incorporated three groups of additional covariates that may influence academic performance: socioeconomic, psychological, and academic factors, with all models adjusted for sex, age, and time to examination (Tab. S10). ECP remained significantly associated with examination ranks across all three models (p = 0.001, 0.007, and 0.006, respectively). The socioeconomic, psychological, and academic models yielded adjusted R² values of 0.256, 0.183, and 0.267, respectively. Compared with the model including only ECP and sleep variables, only the academic model showed a statistically significant improvement in model fit (nested-model F-test, p = 0.105, 0.672, and 0.048, respectively).

## Discussion

Knowing one’s circadian phase is critical for achieving circadian alignment, which is clinically and functionally relevant. Although circadian phase is largely determined by sleep-wake cycles via their control of light exposure, physiological characteristics such as intrinsic period or light sensitivity also affect its precise timing (Fig. 7a). Therefore, studies on real-world associations of circadian phase with functional outcomes often find weak or inconsistent relations, possibly because they primarily rely on sleep-wake behavior. This limitation emphasizes the need for precise and physiologically grounded measures of circadian phase that remain practical and scalable.

**Figure 7.**
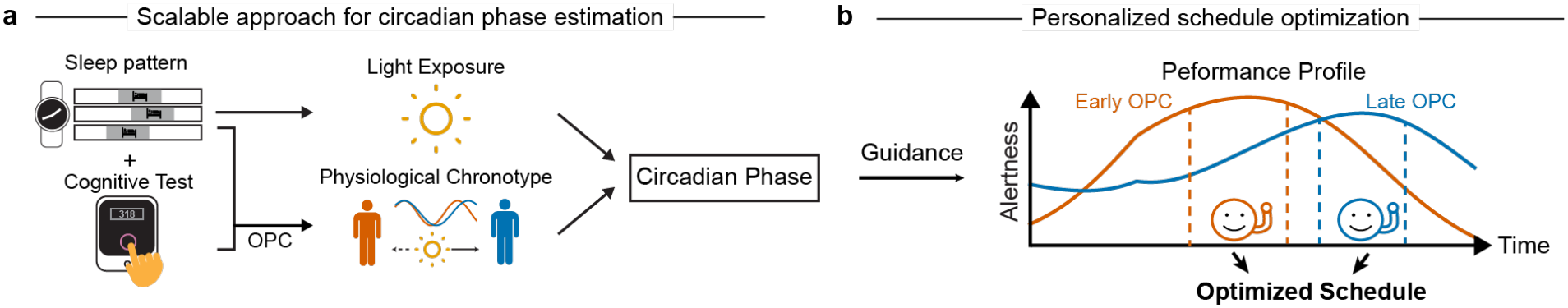
OPC framework enables large-scale estimation of circadian phase and optimization of daily schedules. **(a)** The proposed framework integrates longitudinal sleep–wake patterns and objective cognitive performance measure (PVT) using a mathematical model. Sleep–wake patterns shape light exposure and thereby modulate circadian phase (top), while the model-based proxy of physiological chronotype, reflecting intrinsic circadian properties, is quantified by OPC (bottom). Together, these two complementary axes inform circadian phase (see Tab. S11 for definitions of key terminologies). (b) This framework enables inference of an individual’s circadian-dependent performance profile across the day. It could guide the optimization of work or school schedules by aligning physiological timing with imposed schedules, thereby improving performance and well-being.

In this study, we propose a PVT-derived OPC, a wearable- and mobile-friendly measure for estimating circadian phase beyond sleep-wake behavior (Fig. 7a). In a forced desynchrony cohort, the combination of OPC and sleep timing (ECP) showed a strong association with DLMO, supporting its biological relevance to circadian phase (Fig. 3c). In a real-world adolescent cohort (STEPS), we further found that ECP was significantly associated with university entrance examination ranks (Fig. 6a), providing a model-based explanation for why both sleep timing and measure of physiological chronotype are necessary to capture individuals’ alignment with school schedules. In addition, by combining ECP with sleep behavior variables (TST, SRI), we explained a larger proportion of variance in ATAR (Fig. 6d, e; Tab. S9).

The ability of OPC and ECP to explain functional outcomes may originate from the “synchrony effect” proposed by May and Hasher [55, 56], whereby a performance outcome is optimized when the peak of circadian arousal aligns with the timing of a task. Based on this theory, many studies have investigated the interaction between school schedules and circadian phase [55, 57], suggesting that evening-chronotype students may experience poorer academic performance due to misalignment with early school start times. Consequently, several studies have attempted to delay school start times, although many have reported only small or non-significant improvements in academic outcomes [55, 58]. These limited effects may arise from the lack of precise, individual-level quantification of circadian alignment. Rather than relying solely on indirect behavioral proxies of circadian phase, such as subjective diurnal preference or measured sleep timing, directly quantifying time-specific alertness (Fig. 6b, c) may help capture the alignment between physiological rhythms and task demands. Although our model-based approach provides one way to quantify this alignment, the extent to which predicted alertness influences academic performance, potentially through nonlinear relationships, remains to be established (Fig. S6). Beyond educational settings, our framework may provide a general approach for optimizing schedules by aligning external demands with individual physiological windows of alertness [59] (Fig. 7b). Future prospective studies could therefore use OPC to design personalized schedules and evaluate their impact on performance.

In addition to its functional significance, OPC might have important implications for chronotherapy. Chronotherapy encompasses behavioral and pharmaceutical interventions that either modify sleep-wake rhythms or account for individual circadian phase to improve therapeutic outcomes [60-63]. Central to any chronotherapeutic strategy is the accurate estimation of circadian phase because the optimal timing of treatment depends critically on an individual’s position within their internal biological cycle [64-66]. Despite this well-established rationale, the practical difficulty of estimating circadian phase in real-world conditions has limited its clinical applicability, particularly in pharmaceutical contexts [60, 67]. Recent advances in wearable technology, when integrated with mathematical models of circadian rhythms, offer a promising direction for real-world phase estimation [27-29]. OPC may serve as the final piece of this puzzle, enabling personalized, everyday circadian phase prediction. Future studies could therefore integrate wearable sensors, mathematical sleep-wake models, and OPC to dynamically estimate circadian phase and prospectively evaluate the impact of individually timed therapeutic interventions on clinical outcomes.

For practical implementation, continuous sleep–wake monitoring using wearable devices (typically at minute-level resolution) and brief daily PVT assessments (3.2-minute), potentially administered via mobile devices, are required. Based on the once-daily PVT assessments in the afternoon in the STEPS cohort, approximately 2–3 weeks of data collection may be necessary (see Methods for details). More frequent PVT assessments, as performed in the forced desynchrony cohort, may shorten this period. Further studies are needed to determine the optimal assessment frequency and monitoring duration.

As a final remark, we observed that repeatedly measured PVT data were affected by long-term performance trends. Growth mixture modeling (GMM) identified two distinct patterns of long-term PVT trajectories: increasing, decreasing (Fig. 4d). The decreasing trend may partly reflect the “summer slide” phenomenon in teenagers, in which cognitive and academic performance declines during the vacation periods [68]. However, whether this phenomenon extends to shorter vacation period, particularly the beginning of a school break, remains uncertain. In contrast, the increasing trend may arise from practice effects associated with repeated PVT administration. Previous studies have reported that such practice effects are negligible or non-significant for PVT [69], but this conclusion was derived from analyses focusing on fixed effects across all participants. These results suggest that individual-level heterogeneity in long-term cognitive trajectories may be masked in population-level analyses. Although the differencing method we proposed (Fig. 4e) effectively suppresses baseline trends in PVT performance, a deeper understanding of these dynamics will be necessary when evaluating long-term effects of interventions.

Despite these promising findings, several limitations of this study should be acknowledged. First, OPC was validated in a small sample of Dutch young men (N=6) undergoing a forced desynchrony protocol for DLMO, and in a limited cohort of Australian adolescents for real-world outcomes. Notably, sensitivity analyses revealed that the ECP–DLMO association was sensitive to a single influential observation. Furthermore, sleep and circadian features are known to vary with age, occupation, and cultural background [8]. Therefore, future studies should validate OPC against DLMO and real-world outcomes in larger and more diverse populations to establish the robustness and generalizability of these findings. We also acknowledge that OPC estimation involves several analytical choices, including the regularization penalty, score-weighted averaging, equal weighting of PVT metrics, and exclusion of negative correlations. Although sensitivity analyses demonstrated robustness to different regularization penalties, these choices may still influence OPC estimates. Further studies could evaluate alternative estimation strategies to establish the robustness of OPC across different methodological assumptions.

Second, the STEPS data were collected under real-world conditions using actigraphy and tablet-based PVT assessments. Because the testing environment was not controlled, participants may have experienced distractions during PVT administration. In addition, we used a 3.2-minute PVT, which is shorter than the standard 10-minute PVT for assessing alertness. Nevertheless, data collection through wearable devices and home-based PVT assessment are unavoidable for real-world application. The shortened 3.2-minute PVT protocol has been previously validated as a measure of vigilance [70], and we consider it a practical choice for repeated cognitive testing in large-scale studies. Importantly, despite these minimally controlled conditions, our results demonstrate that individual physiological characteristics can still be extracted when combined with mathematical modeling.

While our multivariable model explained approximately 25.2% of the variance in examination ranks, a substantial proportion remained unexplained. Academic performance is influenced by numerous factors beyond sleep and circadian rhythms, including cognitive ability, prior academic achievement, motivation, and socioeconomic circumstances [71]. Also, circadian and sleep characteristics may have changed between the monitoring period and the examination. Therefore, the observed associations should be interpreted cautiously. Furthermore, 66 of the 205 enrolled participants (32.2%) were excluded due to insufficient actigraphy wear time. Because monitoring compliance may be associated with individual characteristics, such as conscientiousness, that also influence academic performance, this exclusion may introduce selection bias and limit the generalizability of our findings.

Finally, our modeling framework also has limitations. We employed a two-process model integrating circadian pacemaker dynamics with sleep pressure accumulation. Although we personalized the circadian phase component of the model, individual differences may also arise from variability in sleep pressure accumulation and dissipation dynamics. Indeed, previous studies have attempted to personalize the rising speed of sleep pressure to explain differences in habitual sleep duration across individuals [72]. Extending our framework to include personalized sleep pressure parameters could improve predictions of PVT performance and OPC estimation and may further refine recommendations for optimal sleep timing and imposed schedules [59]. Moreover, discrepancies between predicted alertness and observed PVT performance may also reflect non-circadian factors, including environmental distractions, motivation, practice effects, and measurement noise, which could influence OPC estimates.

Together, these findings demonstrate that integrating mathematical modeling with real-world behavioral data enables scalable and physiologically grounded characterization of human circadian function.

## Methods

### Participants and study design

#### Forced Desynchrony cohort

Participants were healthy men recruited for a forced desynchrony study conducted at the human isolation facility of the University of Groningen between February and May 2018 [48]. Eligibility criteria included age between 20 and 30 years, intermediate chronotype, absence of chronic medical conditions or regular medication use, no shift work within the preceding three months, no travel across multiple time zones within the preceding two months, non-smoking status, low caffeine intake (≤4 cups per day), no excessive alcohol consumption (≤3 glasses per day), no recreational drug use within the past year, a body mass index within the range of 18 to 27 kg/m^2^, and successful completion of the Ishihara color blindness test upon arrival. Sleep timing was assessed using the Munich Chronotype Questionnaire, and baseline sleep quality was evaluated with the Pittsburgh Sleep Quality Index. Participants provided written informed consent and received financial compensation. All procedures were approved by the medical ethics committee of the University Medical Center Groningen (NL54128.042) and conducted in accordance with the Declaration of Helsinki (2001). A total of eight Dutch male participants were enrolled. Because DLMO measurements were missing for one or both light conditions (see next paragraph) in two participants, only six participants were included in the analysis.

The study employed a within-subject crossover design, in which each participant completed two experimental conditions (dim light (DL; 6 lux) and bright light (BL; 1300 lux)) separated by a washout period of at least three weeks, with condition order counterbalanced across participants. On the first day of each laboratory session, participants arrived at the isolation facility ten hours before their habitual sleep onset, as estimated by the Munich Chronotype Questionnaire. Upon arrival, participants were fitted with EEG, electrooculogram, and electromyography electrodes, and DLMO was determined via hourly saliva samples collected from seven hours before habitual sleep onset onward.

Following DLMO assessment, participants underwent a 72h forced desynchrony protocol consisting of four successive 18-hour cycles (Fig. 3b), each comprising five hours of sleep and thirteen hours of wakefulness, equating to three complete 24-hour days. Upon waking within each cycle, participants were exposed to either polychromatic white DL (6 lux) or BL (1300 lux), delivered via ceiling-mounted fluorescent light tubes and measured vertically at eye level, for the full 13-hour wake period. Lights were extinguished at the onset of each scheduled sleep period. Two-hourly cognitive test sessions were administered throughout wakefulness, beginning 20 minutes after scheduled awakening, and hourly saliva samples for melatonin and cortisol analysis were collected throughout each wake period. Iso-caloric snacks were provided to participants after each test session, with caloric content individually tailored based on estimated basal metabolic rate. Upon completing the forced desynchrony protocol, participants were offered an additional three-hour sleep opportunity and remained under dim light conditions within the facility. A post-protocol DLMO assessment was then conducted, spanning from nine hours before to two hours after the participant’s next habitual sleep onset, after which participants were permitted to return home.

The DLMO values in previous analysis (Fig. 3c) represent the average across the two conditions, and OPC was estimated from aggregated PVT data across both sessions. For mathematical model simulations, the model was initialized assuming that each participant followed an 8:16 sleep-wake cycle aligned to their habitual sleep onset as guided.

#### STEPS cohort

Participants were from the Study of Teenage Emotions, Performance, and Sleep (STEPS, [50]), which recruited adolescents attending Years 10-12 of high schools in Victoria, Australia. Eligibility criteria included attendance during the final two weeks of a school term, regular use of a smartphone with internet access, and no travel across time zones during the study period. Participants were recruited via online advertisements, printed posters, and in-person outreach in public locations (e.g., shopping malls). Written informed consent was obtained from parents or legal guardians, and participants provided assent, both online and confirmed via telephone. A total of 205 adolescents enrolled in STEPS, and 128 were included in this study (see sampling criteria below).

The study followed the STROBE guidelines for observational studies [73] and CREMAS guidelines for ecological momentary assessment [74]. Data collection was conducted across seven rounds between November 2017 and July 2019. Participants attended an in-person induction session, during which they were trained on all study procedures, including device usage, surveys, and a practice session of the Psychomotor Vigilance Test (PVT). Baseline demographic information was collected via an online survey. Each participant completed a 28-day monitoring period consisting of the final two weeks of a school term followed by two weeks of vacation. During this monitoring period, participants’ sleep-wake patterns and activity were continuously recorded using wrist actigraphy, and daily surveys were completed. Participants were instructed to complete the morning survey upon waking and the afternoon tasks (including PVT and afternoon survey) after school hours. Morning surveys were available from 7:00 AM to 2:30 PM, and afternoon tasks from 3:30 PM to 7:00 PM. Within these windows, hourly reminders were sent until a survey was completed or the time window lapsed. On average, morning surveys were completed within one hour of self-reported wake time. Participants received financial compensation of up to AUD 76, based on daily task completion and performance-based bonuses. All procedures were approved by the Monash University Human Research Ethics Committee (project ID: 10005).

Participants were excluded based on predefined data quality criteria. First, individuals were excluded if inconsistencies were identified between actigraphy and self-reported data, including cases where the morning survey was consistently completed before the actigraphy-defined wake time or when the actigraphy date did not match the reported experimental date. This resulted in the exclusion of 11 participants. Second, participants with insufficient actigraphy wear time were excluded. Specifically, we required that actigraphy wear time exceed 60% of the wake period (defined as the time outside of the main nocturnal rest interval within 24-hour) of whole monitoring period [75] and that participants have at least 14 days meeting this wear-time criterion. An additional 66 participants were excluded based on these criteria. Emphasis was placed on wake-time coverage, as daytime naps may reduce sleep pressure and thus influence afternoon PVT performance. After applying these exclusion criteria, a total of 128 participants were included in the final analysis (Fig. S7).

### Sleep-wake Assessment

#### Forced desynchrony cohort

Sleep-wake states were determined from polysomnography (PSG) recordings during each scheduled sleep episode throughout the forced desynchrony protocol. Sleep stages were scored manually according to the criteria of Rechtschaffen and Kales [76].

#### STEPS cohort

Sleep-wake patterns were measured using wrist-worn actigraphy devices (MiniMitter Actiwatch; Philips Respironics), with data collected in 60-second epochs and analyzed using Actiware software (v6.3.0) with a ‘medium’ sensitivity threshold (40 counts for sleep-wake detection and 10 min of immobility with ≤1 epoch scored as wake for sleep onset and offset). Participants used the device event marker to indicate bedtime (attempt to sleep) and rise time (start of the day). In addition, participants reported bedtime and risetime via a sleep diary adapted from the Consensus Sleep Diary [77]. Actigraphy was scored by first manually inserting rest intervals (time in bed) based on combined actigraphy and diary data. To assure inter-rater reliability, these intervals were reviewed by a second scorer, and discrepancies were resolved via discussion. Actiware then identified sleep periods within the rest intervals using the algorithm (see above).

### PVT assessment and preprocessing

#### Forced desynchrony cohort

Participants went through a 5-min auditory PVT. If a response occurred before the time calculated as the average response time of all test sessions minus two standard deviations, it was defined as an anticipation error. Errors of omission were responses occurring after the time calculated as the average of all test sessions plus two standard deviations.

#### STEPS cohort

The PVT (Joggle Research Inc., Seattle, WA, USA) was administered on an iPad distributed to each participant. Participants were instructed to complete the PVT before the afternoon survey, as the survey contained questions on distraction, effort, and motivation when completing the cognitive tasks. The PVT required participants to respond as quickly as possible to a visual stimulus (a millisecond counter) by tapping the screen, while avoiding premature responses. This study used a validated 3.2-minute PVT protocol [70, 78]. After each response, reaction time was displayed for 1 second, and interstimulus intervals varied randomly between 2-5 seconds. As part of a larger study protocol, participants completed the PVT alongside other cognitive tasks (Visual Object Learning Task to assess visual learning and memory and Balloon Analog Risk Task to assess risk decision-making). Participants were instructed to complete the task in a quiet environment, sitting upright, with the device screen set to maximum brightness. Three PVT metrics were used: the mean of reciprocal reaction times (MeanRRT), the mean of the fastest 10% reciprocal reaction times (Fast10%RRT), and the mean of the slowest 10% reciprocal reaction times (Slow10%RRT).

Because PVT was performed under real-world conditions, performance was susceptible to environmental disturbances. Self-reported testing environments included potentially distracting contexts (e.g., “in the car,” “loud room with friends,” “McDonald’s”). To ensure data quality, we implemented a validation procedure based on reaction time modeling. Reaction times were modeled using a shifted Wald distribution [79], which characterizes decision-making processes via three parameters: minimum reaction time (*θ*), drift rate (*γ*), and boundary separation (*δ*). The distribution has mean 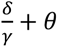 and standard deviation 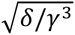 (Fig. S8a). We fixed *θ* = 100 ms and estimated *δ* and *γ* from observed mean and standard deviation of reaction times. We then computed the discrepancy between empirical PVT metrics (Fastest 10%, Slowest 10%, and Moderate 80% reaction times) and those predicted by the fitted distribution. A weighted loss was calculated using weights of 0.1, 0.1, and 0.8 for fastest, slowest, and moderate components, respectively (Fig. S8b). This loss was positively associated with self-reported disturbance levels (Fig. S8c). Based on the mean loss observed at the highest disturbance level, PVT trials with loss > 40 and within-subject z-score > 2.5 were excluded from analysis.

Lastly, we used differences in PVT metrics between neighboring time points for OPC estimation. Because some participants did not complete the PVT on certain days, differences were computed only when consecutive observations were no more than two days apart.

### Conventional chronotypes and sleep metrics

In the STEPS cohort, MEQ and MSFsc were used as chronotype measures. MEQ was assessed twice (once during the school period and once during vacation) and the average of the two scores was used. MSFsc was calculated using midsleep on free days and adjusted for sleep debt accumulated during school days. Because sleep pressure and circadian dynamics differ between school and vacation periods [50, 80], only school-period data were used to compute MSFsc, consistent with previous studies [57, 81].

Total sleep time (TST) was defined as the average daily sleep duration across the entire monitoring period. Sleep regularity was quantified using the Sleep Regularity Index (SRI) [54], calculated as: 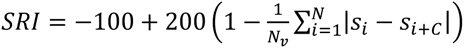, where *s_i_* denotes sleep-wake state (1 = wake, 0 = sleep, NA=actigraphy not worn), *C* is number of epochs within 24h interval, and *N_v_* is the number of valid epoch-by-epoch comparisons, where both *s_i_* and *s_i_*_+*C*_ are not NA. Subscript *i* represented each epoch from recording start to 24 h prior to recording end [82].

### Mathematical model and alertness estimation

To estimate time-varying alertness, which could have influenced PVT performance, we used a physiologically based two-process model of sleep regulation, incorporating both homeostatic sleep pressure and circadian drive. In this model, sleep pressure increases during wakefulness and decreases exponentially during sleep, while the circadian process is modeled as a Van der Pol oscillator that can be modulated by light exposure. See Supplementary Information of our previous study [83] for model detail. We adopted the same model parameters, except that the intrinsic circadian period was fixed at 24.2 hours as used in the original circadian pacemaker model [84]. For the forced desynchrony cohort, light input was modeled according to the experimental conditions (6 or 1300 lux during wakefulness and 0 lux during sleep). Because the two conditions were separated by at least three weeks, simulations were performed separately for each condition. The resulting simulation outputs and PVT data were then pooled across conditions to estimate a single OPC for each participant. For the STEPS cohort, light input was modeled as 250 lux during wakefulness and 0 lux during sleep, representing typical artificial lighting conditions. This framework has been shown to accurately predict circadian phase shifts and alertness dynamics [83].

Finally, real-time alertness was computed as the difference between circadian drive and homeostatic sleep pressure: *AL*(*t*) = *C*(*t*) − *H*(*t*). This formulation has been previously validated against subjective sleepiness measures such as the Karolinska Sleepiness Scale (KSS) and shown to outperform alternative models [51].

### Personalization of circadian phase

To estimate individual differences in circadian phase, we introduced a phase-shift parameter *α* in the circadian component of the model (Fig. 2). The circadian oscillator consists of two state variables, *x* and *x_c_*, representing the core body temperature rhythm and its complementary component. The circadian drive is defined as: 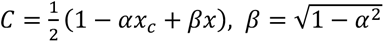. Because *x* and *x_c_* are orthogonal and behave as phase-shifted oscillatory components with nearly equal amplitude (0.55% difference in typical 16:8 light-dark cycle), adjusting *α* results in a temporal shift of the circadian drive while preserving its circadian entrainment structure and circadian amplitude. For each participant, alertness was simulated across a range of *α* values −1 < *α* < 1, and the participant specific *α* was determined with PVT-derived performance (see Results; Fig. 2). The *α* is then mapped to unit of hour following the relation 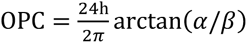.

Although the circadian oscillator model includes additional parameters related to intrinsic period and light sensitivity [85], we chose to use a single parameter α, to represent the overall effect of intrinsic circadian characteristics. In practice, estimating multiple parameters can introduce identifiability issues, particularly in low signal-to-noise settings [86], which is likely the case for real-world PVT data. Therefore, we restrict the model to a single representative parameter. Thus, OPC should be interpreted as a model-derived proxy for variation in circadian timing beyond observed sleep-wake behavior, rather than a direct measurement of specific intrinsic circadian properties such as intrinsic period or light sensitivity.

In the explanatory score calculation (Fig. 2e), the penalty coefficient was set to *λ* = 0.05as a practical choice to discourage extreme phase shifts with marginal improvements in explanatory power. To assess the influence of this choice, we conducted sensitivity analyses across different values of *λ*, confirming that our main findings were robust to the choice of penalty coefficient (Fig. S4).

We use the weighted mean rather than the value of *α* that maximizes the score. In particular, when the score function does not exhibit a clear peak (Fig. S9), relying on maximum score may ignore the overall shape of the score curve. Therefore, we chose the weighted mean as the simplest approach to summarize the overall fit across phase shift while accounting for uncertainty. In addition, we calculate the score-weighted mean of *α* by discretizing the domain of *α*, (−1,1), with a step size of 0.01 and approximating the integral using a finite sum.

Finally, for the STEPS cohort, we evaluated the stability of OPC by examining the convergence of OPC estimates using the first M days of accumulated data 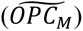. The standard deviation of the last three 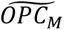 values (*SD*_3_) was used as a convergence index. Individuals with *SD*_3_> 0.5h were excluded (N=12) from subsequent analyses because their OPC estimates were considered unstable with the current data (i.e. longer data is required). The threshold of 0.5h was chosen to match the typical precision of circadian phase measurements [87, 88]. To assess the amount of data required for stable OPC estimation, we further identified the minimum number of days *M* satisfying both 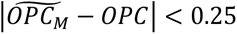 and 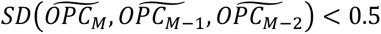 ensuring that estimates from partial data fall within ±0.25 ℎ of the final OPC. In the STEPS cohort, convergence was achieved in 14.5 ± 5.9 days on average (10th-90th percentiles: 7-22 days) among participants meeting the convergence criterion. It suggests that approximately 2–3 weeks of PVT data may be sufficient for stable OPC estimation, although longer observation periods may be required for some individuals. Importantly, convergence does not necessarily establish the measurement reliability or biological accuracy of OPC estimates.

### Statistical analysis

All preprocessing and mathematical model simulations were performed in Python (version 3.11.5). Statistical analyses, including univariate and multivariable linear regression, were conducted in R (version 4.4.2).

Growth mixture modeling (Fig. 4d) was performed using the `hlme` function from the `lcmm` package (version 2.2.1) in R, with class-specific linear time effects and participant-specific random intercepts and slopes. One- to three-class models were fitted using multiple random starts (N=30). Model selection was based on AIC, BIC, SABIC, entropy, class proportions, and average posterior probabilities (Tab. S4). The two-class solution was retained based on AIC, SABIC, and classification certainty, and model-predicted trajectories were presented with 95% confidence intervals.

Linear mixed-effects modelling was performed using lmer function from the lmerTest (version 3.2.1) and lme4 (version 2.1.0) packages. To account for individual variability and enable comparison of PVT-AL effect sizes before and after differencing, predicted alertness and MeanRRT were standardized within each participant before differencing, yielding within-subject z-scores. Models were then fitted with standardized alertness (or *ΔAL*(*α*)) as a fixed effect and participant-specific random slopes, using *α*=0 as the default phase-shift for this analysis (Fig. 4f, right).

Self-reported, via screenshots or photos of the reports, Australian Tertiary Admission Rank (ATAR) was log-transformed to improve normality. Since ATAR ranges from 0-100 (86.95±13.7, min-max: 33.3-99.4), a transformation was defined as scaled ATAR = 2 − *log*_10_(100 − *ATAR* + 1). Following this transformation, the distribution of scaled ATAR did not deviate significantly from normality (Shapiro-Wilk test, *p* = 0.26). As a sensitivity analysis, we repeated the regression analyses using untransformed ATAR and confirmed that both OPC and ECP remained significantly associated with academic performance (Tab. S12).

The SIMEX analysis (Fig. S5) was performed using the simex (version 1.8) package. Participant-specific measurement error standard deviations were estimated as the standard deviations of OPC estimates obtained from 5,000 bootstrap iterations, in which daily PVT sessions were resampled with replacement, and each valid first-difference pair was included as many times as its later session was drawn. Measurement errors were assumed to be independent, normally distributed, and heteroscedastic, with participant-specific standard deviations. Additional Gaussian errors were simulated at four variance inflation levels (λ = 0.5, 1.0, 1.5, and 2.0), with 500 iterations per level. Regression coefficients were then extrapolated to λ = −1 using a quadratic function to estimate their measurement-error-corrected values. Uncertainty was estimated using jackknife variance estimation. The 95% confidence intervals were calculated as the estimated coefficients ± 1.96 times their jackknife standard errors.

The analyses were primarily exploratory and methodological in nature. The OPC framework was developed to quantify circadian phase variation from PVT performance, while several analytical refinements, including first-differencing to address long-term PVT trends and convergence-based exclusion criteria, were introduced following examination of the data. Additional sensitivity analyses were conducted during manuscript revision to assess the robustness of the findings. Accordingly, these analyses should be interpreted as exploratory rather than confirmatory.

## Data Availability

The individual-level data are not publicly available due to ethical and privacy restrictions concerning human research participants. Participants did not consent to public data sharing, and public release would carry a risk of re-identification given the detailed longitudinal sleep–wake patterns and academic outcomes of adolescents and the small sample size of the Groningen cohort. Data may be made available upon reasonable request, subject to institutional approval. Requests may be directed to the corresponding authors, or the relevant institution: Monash University for the STEPS cohort and University Medical Center Groningen for the forced desynchrony cohort.

## Code Availability

The code for sleep model simulations and OPC estimation (including preprocessing, quality control, and convergence testing) is provided as an accompanying ZIP file for peer review and will be made publicly available at https://github.com/Mathbiomed/OPC upon acceptance of the manuscript.

## Author Contribution

Concept and Design by Bei and Kim. Recruitment of participants, Data collection, and some raw data processing by Lok, Hut, Maskevich, Shen, Hand, Wiley and Bei. Development of Algorithm by Lee, Song and Kim. Analysis of data by Lee, Song and Kim. Drafting and revision of manuscript: Lee. Critical revision of the manuscript for important intellectual content: All authors.

## Supplementary Information

Supplementary figures: Figure S1-S9

Supplementary tables: Table S1-S12

## Supporting Information legends

**Figure S1. OPC captures variations in intrinsic circadian period (tau) and light sensitivity (p).** (a) We simulated a typical 16:8 h wake–sleep schedule (wake: 08:00–24:00; sleep: 00:00–08:00) under different combinations of intrinsic circadian period (tau) and light sensitivity (p). For each combination, we identified the OPC that minimized the mean absolute difference in daily alertness profiles between the reference and shifted models, defined as 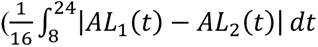, where *AL*_1_, *AL*_2_ are alertness profiles of the reference and shifted models). An illustrative example is shown for τ = 24 h and p = 0.95, yielding an optimal OPC of −0.42 h. Higher p values indicate lower light sensitivity. See [85] for detailed descriptions of these parameters. (b) Heatmap of optimal OPC values across τ = 23.5–24.7 h (24 uniformly spaced intervals) and p = 0.001–1 (20 logarithmically spaced intervals), following the parameter ranges in [85]. (c) Heatmap of the corresponding minimum errors, showing generally low errors across the parameter space, except at extreme combinations of short intrinsic period and high p values (low light sensitivity).

**Figure S2. Association between conventional chronotypes and sleep variables.** MSFsc was significantly associated with both TST (*R*^2^ = 0.074, *p* = 0.003, *β* = −0.008(−0.013, −0.003)) and SRI (*R*^2^ = 0.070, *p* = 0.004, *β* = −0.047(−0.078, −0.015)), whereas MEQ was significantly associated with SRI (*R*^2^ = 0.156, *p* < 0.001, *β* = 0.455(0.258,0.651)) but not TST (*R*^2^ = 0.022, *p* = 0.114, *β* = 0.027(−0.007,0.060)). These correlations are descriptive and reported p-values are unadjusted for multiple comparisons.

**Figure S3. Association between conventional chronotypes and academic performance.** Two conventional chronotypes, MSFsc (left; *R*^2^ = 0.019, *p* = 0.203, *β* = −0.044 (−0.111,0.024)) and MEQ (right; *R*^2^ = 0.008, *p* = 0.411, *β* = 0.004(−0.006,0.015)) are not significantly correlated with entrance exam rank.

**Figure S4. Sensitivity analysis of OPC estimates and their associations with academic performance across regularization penalties.** (a) OPC was re-estimated across different regularization penalties. Gray lines represent individual participants, and the black line represents the population mean. Increasing *λ* generally shifted OPC estimates toward zero, although only six among 128 participants exhibited substantial changes beyond the penalty used in the primary analysis (*λ* = 0.05). (b, c) Associations of OPC and ECP with log-transformed ATAR at *λ* = 0.01 (b) and *λ* = 0.10 (c), respectively (n = 88 for each analysis). At *λ*= 0.01, both OPC (*β* = −0.050, 95% CI [−0.093, −0.007], *R*² = 0.059, *p* = 0.022^∗^) and ECP (*β* = −0.062, 95% CI [−0.102, −0.022], *R*² = 0.097, *p* = 0.0031^∗∗^) were significantly associated with ATAR. Similarly, at *λ* = 0.10, significant associations persisted for OPC (*β* = −0.079, 95% CI [−0.133, −0.024], *R*² = 0.087, *p* = 0.0052^∗∗^) and ECP (*β* = −0.099, 95% CI [−0.150, −0.048], *R*² = 0.149, *p* < 0.001^∗∗∗^).

**Figure S5. Bootstrap uncertainty estimates of OPC and ECP and their associations with academic performance.** OPC uncertainty was estimated using 5,000 bootstrap iterations, in which daily PVT sessions were resampled with replacement and OPC was re-estimated. Points represent bootstrap mean estimates, and horizontal error bars indicate 95% bootstrap confidence intervals. Associations between log-transformed ATAR and (a) OPC or (b) ECP were assessed using simulation–extrapolation (SIMEX) regression to account for uncertainty in the predictors [89]. Both OPC and ECP were significantly associated with ATAR (OPC: *β* = −0.110, 95% CI [−0.170, −0.050], *p* < 0.001^∗∗∗^; ECP: *β* = −0.130, 95% CI [−0.187, −0.073], *p* < 0.001^∗∗∗^). Solid lines represent SIMEX-fitted regression relationships, and shaded areas indicate 95% confidence intervals derived from the jackknife-based variance estimates provided by the SIMEX procedure [89].

**Figure S6. Associations between simulated school-time alertness and academic performance.** Alertness profiles were simulated using each participant’s sleep-wake patterns, and the mean area under the alertness curve (AUC; as in Fig. 6b) was calculated during typical school hours (09:00–15:00) on weekdays throughout the school period. Simulations were performed using either (a) a default OPC of 0 h or (b) each participant’s individually estimated OPC. Under the default OPC (a), simulated alertness was not significantly associated with log-transformed ATAR (*β* = −0.020, 95% CI [−0.133, 0.093], *R*² = 0.001, *p* = 0.725). In contrast, using individualized OPC estimates (b), simulated alertness showed a significant positive association with log-transformed ATAR (*β* = 0.106, 95% CI [0.002, 0.209], *R*² = 0.046, *p* = 0.046*).

**Figure S7. Participant inclusion and exclusion diagram.** A total of 205 participants were initially enrolled. Of these, 11 participants were excluded due to inconsistencies between actigraphy and self-reported data. An additional 66 participants were excluded due to insufficient actigraphy wear time, defined as wear time covering less than 60% of the wake period (all time outside the main nocturnal sleep period) or fewer than 14 days meeting this criterion. After applying these criteria, 128 participants were included in the final analysis. 12 participants were further excluded because of unstable OPC estimates and 28 did not provide ATAR records.

**Figure S8. Validation of PVT trials using a shifted Wald reaction time model. (a)** Reaction times were modeled using a shifted Wald distribution characterized by minimum reaction time (θ), drift rate (γ), and boundary separation (δ). The distribution captures evidence accumulation processes underlying decision-making. The mean and standard deviation of the distribution are given by δ/γ + θ and √(δ/γ³), respectively. **(b)** For each PVT trial, model-predicted reaction time statistics were compared with empirical metrics, including the fastest 10%, slowest 10%, and moderate 80% reaction times. Deviations between predicted and observed values were combined into a weighted loss function (weights: 0.1, 0.8, 0.1 for fastest, moderate, and slowest components, respectively). **(c)** The resulting loss increased with self-reported disturbance during task performance, indicating that higher loss reflects reduced data quality (Kendall rank correlation). Based on this relationship, trials with loss > 40 and within-subject z-score > 2.5 were excluded from analysis.

**Figure S9.** Two example score curves from the STEPS cohort. Panel **(a)** shows a clear score peak, whereas panel **(b)** shows a relatively flat score curve. In such case, score-weighted mean provides a more robust estimate by reflecting the overall shape of the score curve rather than relying solely on the maximum score.

**Table S1. Comparison of regression models predicting DLMO using midsleep, OPC, and ECP.** Three linear regression models were fitted to predict DLMO using midsleep alone, midsleep and OPC as separate predictors, or ECP. Model performance was evaluated using the R², adjusted R², and leave-one-out RMSE (LOO RMSE). Regression coefficients (β) are presented with their 95% confidence intervals in parentheses. The LOO RMSE was calculated as the square root of the mean squared prediction errors across all six leave-one-out iterations, with each participant excluded once and their DLMO predicted using the model fitted to the remaining participants. (*p* < 0.1′, *p* < 0.05^∗^, *p* < 0.01^∗∗^)

**Table S2. Sensitivity analysis of the DLMO–ECP regression model.** Individual ECP and DLMO values are presented for each participant. DLMO values represent the average of measurements obtained under dim-light and bright-light conditions, with the individual measurements shown in parentheses (dim light, bright light, respectively). DLMO = 0 h and HSON = 0 h indicate midnight. Cook’s distance was calculated to assess the influence of each participant on the regression model. Leave-one-out (LOO) analysis was performed by excluding each participant in turn and refitting the linear regression model (DLMO ∼ ECP). The resulting slope, R², and p-value are reported for each LOO model. LOO prediction error was calculated as the difference between the observed DLMO and the DLMO predicted for the excluded participant using the model fitted to the remaining participants.

**Table S3. Sociodemographic Variables (N=205)**

**Table S4. Model fit and classification statistics for growth mixture models with one to three latent classes.** Growth mixture models with one, two, and three latent classes were fitted to longitudinal PVT performance data. Model fit was evaluated using the Akaike information criterion (AIC), Bayesian information criterion (BIC), and sample-size-adjusted Bayesian information criterion (SABIC), with lower values indicating better fit. Classification certainty was assessed using normalized entropy (range: 0–1) and average posterior probability (APP), with higher values indicating greater certainty. Class N (%) represents the number and proportion of participants assigned to each latent class based on their highest posterior probability. NA indicates not applicable.

**Table S5. Comparison of demographic, sleep, PVT, and academic characteristics between participants with stable and unstable OPC estimates.** Participants were classified into stable (n = 116) and unstable (n = 12) groups based on the OPC convergence criterion. Continuous variables are presented as mean (SD), and sex as count (percentage). Group differences were assessed using the Wilcoxon rank-sum test for continuous variables and Fisher’s exact test for sex. P-values were adjusted for multiple comparisons using the false discovery rate (FDR) method. No significant differences were observed between groups, either before or after FDR adjustment. Sample sizes (N) vary across variables due to missing participant data. DIST and EFF represent self-reported distraction and effort during PVT trials, respectively, each rated on a scale from 0 to 10.

**Table S6. Comparison of demographic, sleep, and circadian characteristics between participants with and without available ATAR data.** Among 116 participants with stable OPC estimates, 88 provided ATAR data, while 28 did not. Continuous variables are presented as mean (SD), and sex as count (percentage). Group differences were assessed using the Wilcoxon rank-sum test for continuous variables and Fisher’s exact test for sex. P-values were adjusted for multiple comparisons using the false discovery rate (FDR) method. No significant differences were observed between groups, either before or after FDR adjustment.

**Table S7. Comparison of regression models predicting academic performance using midsleep, OPC, and ECP.** Three linear regression models were fitted to predict ATAR (log transformed) using midsleep alone, midsleep and OPC as separate predictors, or ECP. Model performance was evaluated using the R², adjusted R², and leave-one-out RMSE (LOO RMSE). Regression coefficients (β) are presented with their 95% confidence intervals in parentheses. The LOO RMSE was calculated as the square root of the mean squared prediction errors across all leave-one-out iterations, with each participant excluded once and their ATAR predicted using the model fitted to the remaining participants. (*p* < 0.05^∗^, *p* < 0.01^∗∗^, *p* < 0.001^∗∗∗^)

**Table S8. Sensitivity analysis of the associations with academic performance across different OPC convergence thresholds.** Linear regression analyses were performed to assess the associations of midsleep, OPC, and ECP with academic performance under different convergence thresholds ( ∞ denotes all participants retained). Number of eligible participants increases with lenient threshold and all 94 participants with available ATAR data are included when convergence threshold is not applied. Regression coefficients (β) are presented with 95% confidence intervals in parentheses, along with R² and p-values. The associations of OPC and ECP with academic performance remained statistically significant across all thresholds. *p* < 0.1′, *p* < 0.05^∗^; *p* < 0.01^∗∗^; *p* < 0.001^∗∗∗^.

**Table S9. Multivariable Linear Regression of Examination ranks** (log-transformed ATAR). Regression coefficients (β) are presented with 95% confidence intervals in parentheses, along p-values. *p* < 0.1′, *p* < 0.05^∗^; *p* < 0.01^∗∗^. N=88, *R*^2^ = 0.252, adjusted *R*^2^ = 0.216.

**Table S10. Multivariable linear regression of examination ranks (log-transformed ATAR) adjusted for socioeconomic, psychological, and academic covariates.** All three models included ECP, SRI, TST, its quadratic term (TST²), sex, age, and the time interval between monitoring and examination. The socioeconomic model additionally included employment status and race; the psychological model included depressive symptoms, anxiety, fatigue, and daytime sleepiness; and the academic model included self-efficacy for self-regulated learning and test anxiety. Depressive symptoms, anxiety, and fatigue were assessed using the respective Pediatric Patient-Reported Outcomes Measurement Information System (PROMIS) [90] short forms. Daytime sleepiness was assessed using the Epworth Sleepiness Scale (ESS) [91], self-efficacy using the Self-Efficacy for Self-Regulated Learning Subscale (EFFI) [92], and test anxiety using the Test Anxiety Inventory (TAI) [93]. Not employed, White, and male were used as the reference categories for employment status, race, and sex, respectively. Regression coefficients (β) are presented with 95% confidence intervals in parentheses, along with p-values. The R² values were 0.355, 0.291, and 0.347, and the adjusted R² values were 0.256, 0.183, and 0.267 for the socioeconomic, psychological, and academic models, respectively. Nested-model F-tests were performed to compare each extended model with the model including only ECP and sleep variables, using the same subset of participants (N=84, after excluding four participants without information on time to VCE) for each comparison (p = 0.105, 0.672, and 0.048, respectively).

**Table S11. Definitions of key circadian concepts.**

**Table S12. Sensitivity analysis with untransformed academic performance.** The regression analyses presented in Fig. 6a were repeated using untransformed ATAR. N=88. *p* < 0.1′, *p* < 0.001^∗∗∗^

